# BEYOND *CYP2C19*: A MULTI-OMICS MACHINE LEARNING MODEL FOR CLOPIDOGREL RESPONSE IN AFRICAN AMERICANS

**DOI:** 10.64898/2026.12.23.26371360

**Authors:** Anmol Singh, Guang Yang, Cristina Alarcon, Lisa Yanek, Lew Becker, Nauder Faraday, Edith Nutescu, Travis O’Brien, Matthew Tuck, Li Gong, Teri Klein, David Meltzer, Julie Johnson, Jean Malave, Larisa H. Cavallari, April Barbour, Minoli A Perera

**Affiliations:** Department of Pharmacology, Feinberg School of Medicine, Northwestern University, Chicago, IL; St Jude Children’s Research Hospital, Memphis, TN; Department of Medicine, Johns Hopkins University School of Medicine, Baltimore, MD; Department of Anesthesiology and Critical Care Medicine, Johns Hopkins University School of Medicine, Baltimore, MD; University of Illinois Chicago, Chicago, IL; George Washington University, Washington, DC; Veterans Affairs Medical Center, Washington, DC; Stanford University, Stanford, CA; University of Chicago, Chicago, IL; The Ohio State University, Columbus, OH; University of Florida, Gainesville, FL

## Abstract

**Background:** Clopidogrel non-response disproportionately affects African Americans (AAs) and contributes to adverse cardiovascular outcomes, with existing predictors explaining limited response variability in this population. Polygenic risk scores (PRSs) lack diverse representation and other molecular datatypes.

**Methods:** We evaluated whether integrating genomic, platelet transcriptomic, and demographic data using machine learning could improve prediction of platelet reactivity units (PRU) in AAs. PRSs for ADP-induced platelet aggregation were constructed using PRS-CS and the summary statistics from an AA genome-wide association study in GeneSTAR (N = 726). Platelet RNA-seq data from 110 participants was used to build gene expression imputation models via PrediXcan, and a transcriptome-wide association study (TWAS) of platelet aggregation was conducted in 617 independent AA individuals. Summary statistics from the TWAS were used to build the Polygenic Transcriptome-wide Risk Score (PTRS). Four models adjusted for age and sex were evaluated: (1) genotype alone (PRS), (2) gene expression only (PTRS), (3) a linear combination of PRS and PTRS, and (4) multi-omic XGBoost models using either 163,000 LD-pruned SNPs or 120 genomic principal components (PCs) and imputed transcriptomes. Performance was assessed in an independent cohort of AA clopidogrel-treated patients (N = 143) using ΔR^2^ for PRU compared to a baseline model (age, sex, diabetes, plus previously identified genetic predictors; R^2^ = 0.096).

**Results:** The XGBoost model incorporating imputed platelet gene expression and genomic PCs performed best, improving model fit by ΔR^2^ = 0.081. This outperformed PRS-based and expression-only models (ΔR^2^ = 0.015–0.029). In multivariate analysis, XGBoost, in addition to known clinical and genetic predictors, explained 16% of the variability in PRU. *PEAR1* and *GSTM1* expression were highly influential in the model. Top-weighted PCs captured signals that were enriched in the platelet-derived growth factor receptor (PDGFR) pathway and *TBXA2R* variants.

**Conclusion:** Integrating multi-omic data via XGBoost substantially improves clopidogrel response prediction in AAs.

**Key Points:**

- An XGBoost model combining genotype and platelet transcriptome data improves predictability of clopidogrel response in African Americans
- Important insights into the molecular determinant of platelet response can be ascertain through machine learning methodology.

## Introduction

Clopidogrel is widely used with over 3 million patients taking the drug in the United States alone^1^. Clopidogrel is generally given to patients who have had a recent ischemic event, acute coronary syndrome (ACS), and/or percutaneous coronary intervention (PCI) to prevent atherothrombosis and recurrent ischemic events.^2,3^ There is a wide variability in response to the drug, however, with as many as 25-30% of patients in clinical settings showing non-response to clopidogrel or high platelet reactivity while on the drug.^4^ High-on-treatment platelet reactivity (HTPR) is associated with future major adverse cardiovascular events (MACEs) such as myocardial infarction (MI) and stroke due to insufficient inhibition of platelet aggregation.^4^ African Americans (AAs) have a much higher incidence of HTPR and MACE while on clopidogrel compared to other populations.^5^ Genetic and genome-wide association studies (GWASs) have identified variants within the *CYP2C19* gene such as *CYP2C19*\*2 (rs4244285), *CYP2C19*\*3 (rs4986893), and *CYP2C19*\*17 (rs12248560) have been shown to have a large impact on clopidogrel response with *CYP2C19*\*2 and *3 leading to increased risk of non-response and *17 leading to an increased risk major and minor bleeding ^5-9^. While these variants explain more variability than clinical factors such as age, sex, or diabetes, they still explain only 12% of the variability in clopidogrel response in European populations.^10^ These variants explain far less variability in clopidogrel response in African populations, however, and *CYP2C19*\*3 is extremely rare in AAs.^5^ Several publications in AA cohorts have found other variants that may be implicated in clopidogrel response variability such as rs7807369^5^ in *THSD7A*. However, these variants still leave a large proportion of variability in clopidogrel response left unexplained.

Polygenic Risk Scores (PRSs) have gained traction in the genomics space because of their ability to aggregate small effects from many variants throughout the genome to determine a patient’s risk for a phenotype. This has been seen in a wide variety of phenotypes such as chronic kidney disease^11^, diabetes^12^, and coronary artery disease^13^. This has been able to improve risk prediction of phenotypes in several models; however, similar problems present for GWASs also exist for PRSs. Mainly, PRSs have limited transferability across ancestries and since most PRSs are built in European populations.^14^ For clopidogrel response, specifically, a PRS built by the International Clopidogrel Pharmacogenomics Consortium (ICPC) in Europeans^15^ was not predictive of PRU in AAs. Generally, unless the phenotype has high heritability, PRSs still tend to add only a marginal improvement in variance explained for phenotypes^16^.

Other “omic” data such as transcriptomics, DNA methylation, and proteomics have been shown to play an important role in phenotype variability when compared to genomics^17^. Methods such as PrediXcan have been created to impute the transcriptome of study participants using genotype data. Transcriptome data can be very costly to generate, and transcriptomic effects on disease or drug response are thought to be tissue-specific. Many of these tissues may be inaccessible and thus unavailable in large databases. Using imputed transcriptome data can combat these issues by generating transcriptome data using only a person’s genotype data. Furthermore, since imputed transcriptome data measures genetically regulated gene expression, thus eliminating reverse causality of disease-related changes by establishing a direct link between DNA and the phenotype being assessed. Integrating other “omic” data types together has become more commonplace to ascertain a clearer picture of what is affecting phenotypes. Integration of DNA methylation into eQTL analyses enables the identification of epigenetic contributions of gene expression regulation^18^. Others have shown that integrating genomic data with proteomic data can identify candidate plasma biomarkers for lung cancer^19^. These methods are underutilized for drug response phenotypes, especially in AA populations.

Machine Learning (ML)-based PRS methods have been created to assess non-linear relationships between covariates, phenotypes, and genotypes. One study utilized ML to incorporate genetic and non-genetic risk factors to create a more accurate risk prediction model for Alzheimer’s disease in European populations ^20^. Another study utilized ML to include PRS as a covariate in a machine-learning based polygenic model to improve predictions in a multi-ancestry cohort for BMI, cholesterol, and blood pressure by 43-77% over traditional PRS models^21^. These studies show that ML-based polygenic methods can improve risk predictions for phenotypes. However, they are underutilized for AAs and drug phenotypes, and they still lack incorporation of other omic data such as transcriptomics.

Based on this, we aimed to improve our understanding of clopidogrel non-response by building a ML risk score model integrating genomics and imputed platelet transcriptomes. This model was compared to traditional PRSs, models using just imputed gene expression (PTRS), and known predictors of clopidogrel response (genotypic and clinical variables) to assess the added value of analyzing non-linear interactions between SNP and transcriptome data as well as the added value of the transcriptome data itself in clopidogrel response prediction.

## Materials and Methods

### Genetic Study of Atherosclerosis Risk (GeneSTAR) Cohort

The detailed design of GeneSTAR has been reported in prior studies^22-24^ and in the supplemental methods.

Whole-genome sequencing (∼30× average depth, aligned to GRCh38) was performed through the NHLBI Trans-Omics for Precision Medicine (TOPMed) program (dbGaP accession phs001218, Freeze 10; N = 764) ^24-26^. Sequencing was conducted at the Broad Institute, Macrogen, and Illumina, with centralized quality control and joint variant calling performed by the TOPMed Informatics Research Center ^24-26^. We excluded SNPs with a MAF<0.01 leaving 21,172,072 SNPs remaining for our analysis.

RNA-sequencing was performed on platelet samples as described in Kammers et al (2021)^27^. After the raw fastq files for the RNA-seq data were generated, RNA-seq QC was performed by first running fastQC to analyze the quality of the fastq files. Next, fastp^28^ was used to trim the sequencing reads, removing adaptor-related sequences and reads with ≥3 consecutive bases with an aggregate quality score of <20. Then, we used STAR version 2.5.2^29^ to align the reads to the Gencode version 46 genome and transcriptome. The transcriptome BAM files were then used as input into Salmon^30^ to generate transcript quantifications. Finally, gene-level raw counts and Transcripts per Million (TPM) for all 63,086 Gencode version 46 genes were generated using the tximport^31^ package in R version 4.4.0 from the Salmon output. PCA was done to analyze any abnormalities in expression (Supplemental Figure 1). The TPMs were then log-normalized by using the formula: log2(TPM+1) to standardize expression values.

### ACCOuNT Clopidogrel Cohort

African American participants on clopidogrel were recruited through African American Cardiovascular Pharmacogenomics Consortium (ACCOuNT) as previously described.^32^ The study protocol was approved by the University of Chicago, University of Illinois, Chicago, Northwestern University, George Washington University, and the DC Veterans Administration Hospital Institutional Review Boards. All participants provided written consent before the start of the study procedures. In this study, 154 self-identified AA participants were administered a daily dose of 75 mg of clopidogrel for a minimum of 15 days. Blood samples were collected after the last dose and into sodium citrate-vacutainers. Samples were analyzed within 4 hours of collection at Northwestern Memorial Hospital diagnostic laboratory, the Washington, DC Veterans Affairs Medical Center, or at George Washington University using the VerifyNow platform, which provided a P2Y12 reaction unit (PRU) value.

DNA was isolated from a blood sample using the Gentra Puregene Bood kit from Qiagen (Maryland, USA). DNA samples were genotyped using the Illumina Infinium Multi-Ethnic Global Kit (MEGA) at the University of Chicago Functional Genomics Core using standard protocols. Genotyping calls were created by Genome Studio using a 0.15 GenCall score cutoff. Standard quality control (QC) procedures were implemented as described in Supplementary Methods. After the quality control measures, genotyping data was imputed using the TOPMed imputation server and the TOPMed imputation panel. SNPs with minor allele frequencies (MAF) < 0.01 and imputation scores <0.8 were removed.

### GWAS and Traditional PRSs in GeneSTAR Cohort

GWAS was performed on platelet aggregation induced by 10 μm ADP in all GeneSTAR participants that had a non-missing phenotype (N=726). ADP 10 μm was used as it was the aggregation measure within the study that closely correlates with PRU^33^. ADP 10 μm induced aggregation was normalized to have the same distribution as PRU in the ACCOuNT clopidogrel cohort to ensure comparability ^34^. Since the GeneSTAR cohort consisted of related individuals, we used linear mixed models to account for relatedness with GCTA to perform the GWAS. We used age, sex, and the first two ancestral PC’s as covariates in the GWAS as done in the original GeneSTAR GWAS.

The GWAS conducted in the GeneSTAR cohort for ADP 10 μm was used to generate weights for traditional PRS models using several methods: Pruning and Thresholding (P+T), LDPred^35^, and PRS-CS^36^, with detailed settings in supplemental methods.

### Imputing Platelet Transcriptome using PrediXcan

We used participants of GeneSTAR that had platelet RNA-seq data (N=110) to create transcriptome prediction models using PrediXcan. We then imputed the platelet transcriptome in the following cohort with both platelet aggregation and genomic data available: the remaining GeneSTAR AA (N=617) and the ACCOuNT clopidogrel cohorts (N=143). One participant in the GENESTAR RNA-seq cohort did not have platelet aggregation measures, leaving 617 participants for transcriptome imputation. For this, we first generated genotype dosage data for all cohorts using PLINK^37^for all SNPs with a MAF>0.01 leaving 14,382,464 SNPs. Next, we calculated PEER factors using peertool^38^ for the 20,065 protein-coding genes in the Gencode version 46 gtf file^39^ model. We then generated PrediXcan model weights in the RNA-seq cohort using the default PrediXcan settings. After weights were generated, we filtered the model to genes that were well predicted, defined by the authors of PrediXcan as having a rho_avg>0.1 and a prediction p-value<0.05, leaving 1,295 genes as well predicted (Supplemental Table 1). We then imputed the expression for these 1,295 genes in the external cohort (N = 617) described above using the PrediXcan.py script provided by the PrediXcan github repository (https://github.com/hakyimlab/predixcan) in Python version 3.10.1. We used the default parameters as well as genotype dosage and sample list files to complete these predictions for both cohorts.

### Transcriptome Risk Score Generation

Using the imputed platelet transcriptome in the GeneSTAR samples with no RNA-seq data, we performed a TWAS using 10 μm ADP-induced platelet aggregation, similar to the GWAS described previously. We limited our TWAS to the imputed platelet expression values for 1,295 well predicted genes.

This TWAS was then used to inform PTRS^40^ models which were constructed using the SPrediXcan2PTRS program made by the PrediXcan authors. For this, we tested two methods to perform the PTRS: clumping and elastic net with a grid search to help determine the most optimal hyperparameters. The full list of combinations tested are in the supplemental methods.

### Multi omic Risk Score Models

To understand the value of incorporating platelet transcriptome data for clopidogrel non-response prediction, we performed a linear combination of PRS and PTRS, and to understand if there was any value in incorporating non-linear interactions between genomic and transcriptome data, we generated multi-omic XGBoost models. Two XGBoost implementations were tested: one using 163,000 LD-pruned SNPs (r^2^ < 0.8, p < 0.05) and another using 120 genomic principal components (PCs), calculated using the pca function from PLINK version 1.9 on all SNPs, for dimensionality reduction of genotypes. All models were adjusted for age and sex and models using SNP data instead of PCs were also adjusted for the first two ancestral PCs. For the linear combination, we performed a linear regression using the lm package in R version 4.4.0 to determine the weights for the PRS and PTRS scores in the ACCOuNT clopidogrel cohort. Participants of the GeneSTAR cohort that had extreme values for platelet aggregation defined as values 3 or more standard deviations away from the mean were removed since XGBoost models are sensitive to extreme outliers in data. This left 608 participants for training for the XGBoost models. For both XGBoost models, we performed hyperparameter tuning (Parameters shown in the supplemental methods). After hyperparameter tuning, we fit the model with the optimal hyperparameters in the GeneSTAR cohort and used this model to generate predictions in the ACCOuNT clopidogrel cohort using the. fit() and .predict() functions from sci-kitlearn respectively. We used the feature importance tool to analyze the most important features in the model and the weights of each feature.

### Evaluation of Models in Clopidogrel Cohorts

We evaluated all models generated using ΔR^2^ over clinical predictors of clopidogrel response (age, sex, and diabetes) as well as genotypic predictors of clopidogrel response (*CYP2C19*\*2^41^, *CYP2C19*\*17^41^, rs1045642^42^ in *ABCB1*, rs2046934^43^ in *P2YR12*, rs7807369^5^ in *THSD7A*, and rs12041331^44^ in *PEAR1*) identified in prior studies to understand what our model adds over current predictors of clopidogrel response in the ACCOuNT Clopidogrel cohort. ΔR^2^ was calculated by subtracting the R^2^ of a linear regression model containing only known predictors (either genotypic, clinical, or both) from the R^2^ of a linear regression model containing known predictors plus our XGBoost model, with PRU as the phenotype. These linear regression models were constructed using the lm function in R version 4.4.0. *CYP2C19*3* was not included due to its low MAF in AAs and hence our cohort. Using the stepAIC package in R version 4.4.0, we performed a stepwise regression using all the predictors to determine the total variability explained and what is considered a significant predictor of clopidogrel response indicated by what predictors are left in the final model. We also used High on Therapy Response (HTPR, PRU > 208) to stratify patients into high or low aggregation. We calculated the Receiver Operator Curves (ROC) and Area under the Curve (AUC) as well as the Precision-Recall curves (PRC) and Area Under Precision-Recall Curve (AUPRC) for each model using the pROC and PRROC packages in R version 4.4.0 respectively. AUC was used to assess general discrimination of models, and AUPRC was used to assess case discrimination (i.e., those that have HTPR while on clopidogrel). PRU was normalized to have the same distribution as ADP 10 μm induced aggregation from the GeneSTAR cohort to ensure comparability. Finally, to assess the biological validity and interpretability of highly-weighted genomic PC’s we ran gProfiler^45^ to conduct an over-representation analysis to identify if high contributing SNPs in the top 5 PCs (defined as the 1000 SNPs with the largest factor loading magnitude for a PC) are enriched in platelet, coagulation, or related pathways. For this we used the g:GOst tool and input the top SNPs for each PC into separate queries using the tool. The tool then uses Ensembl^46^ to map each SNP to genes which then is used to conduct the over-representation analysis. The analysis utilizes Gene Ontology (GO)^47^, KEGG^48^, and Reactome^49^ pathways as functional pathways. A full list of SNPs and their factor loadings for each PC that were input into gProfiler are listed in the supplement (Supplemental Tables 2-6). For the analysis, multiple testing corrections are done by using an adapted version of the false discovery rate (FDR). Briefly, FDR assumes gene pathways are independent, but in biology, pathways overlap heavily. The custom multiple testing correction implemented by gProfiler mathematically accounts for this overlap, preventing over-penalizing results. A significant over-representation for a pathway is defined as a P_adj_<0.05.

## Results

### Cohorts

The clinical characteristics for the GeneSTAR cohort (N = 726) and the ACCOuNT cohort (N = 143 on clopidogrel) are shown in Table 1. Both cohorts clustered between the 1000 Genomes Phase 3 CEU and YRI samples in PC space as expected (Supplemental Figure 2). Associations between clinical variables and platelet aggregation (ADP 10 um) for the GeneSTAR cohort are listed in the supplement (Supplemental Table 7).

**Table 1:**
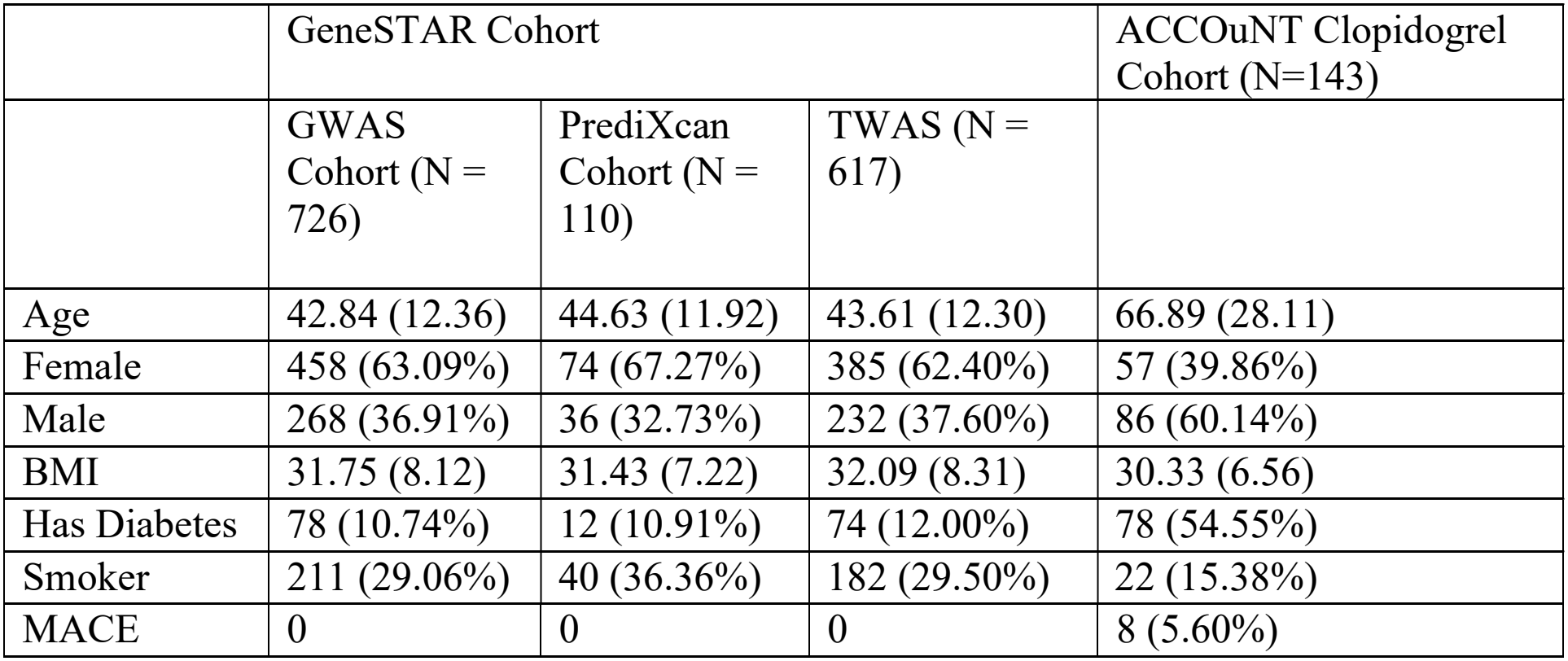
Characteristics of Cohorts used in Analysis. Values are either Mean (Standard Deviation) or Number of Participants (% of Cohort). One GeneSTAR RNA-seq participant was missing platelet aggregation data and thus only 109 GWAS participants had to be removed when doing the TWAS.

|  | GeneSTAR Cohort |  |  | ACCOuNT Clopidogrel Cohort (N=143) |
|  | GWAS Cohort (N = 726) | PrediXcan Cohort (N = 110) | TWAS (N = 617) |  |
|---|---|---|---|---|
| Age | 42.84 (12.36) | 44.63 (11.92) | 43.61 (12.30) | 66.89 (28.11) |
| Female | 458 (63.09%) | 74 (67.27%) | 385 (62.40%) | 57 (39.86%) |
| Male | 268 (36.91%) | 36 (32.73%) | 232 (37.60%) | 86 (60.14%) |
| BMI | 31.75 (8.12) | 31.43 (7.22) | 32.09 (8.31) | 30.33 (6.56) |
| Has Diabetes | 78 (10.74%) | 12 (10.91%) | 74 (12.00%) | 78 (54.55%) |
| Smoker | 211 (29.06%) | 40 (36.36%) | 182 (29.50%) | 22 (15.38%) |
| MACE | 0 | 0 | 0 | 8 (5.60%) |

### Comparisons of general model performance metrics

As a general comparison for each model, we looked at the RMSE in the training cohort (GeneSTAR), the correlation between observed and predicted values for PRU in the ACCOuNT clopidogrel cohort, and the AUC/AUPRC using HTPR to stratify patients into HTPR (PRU>208) and no HTPR (PRU≤208) groups. The best correlation to PRU (corr) and AUC was found with the XGBoost model using PCs and gene expression (corr = 0.26 (P=2E-3), AUC = 0.67); Table 2; Figure 1). We found that while the best performing PRS and linear combination of PRS + PTRS had lower training RMSE than the XGBoost models. They underperformed XGBoost in the independent clopidogrel cohort with much lower correlation to PRU and AUC (Table 2), indicating that these models may be overfitted to the training data. When looking at the ROC and PRC plots, we found that while all models had better AUC and AUPRC than random chance, the XGBoost model had both the highest AUC (AUC = 0.67) and AUPRC (AUPRC=0.58; Figure 1). Interestingly, even though PRS-CS had an AUC similar to the XGBoost Model (AUC=0.67; Figure 1; Table 2), its AUPRC was much lower (AUPRC=0.38; Figure 1) indicating lower precision or larger false positive rate. A full list of the models tested and relevant predictive metrics is available in the supplement (Supplemental Table 8).

**Figure 1:**
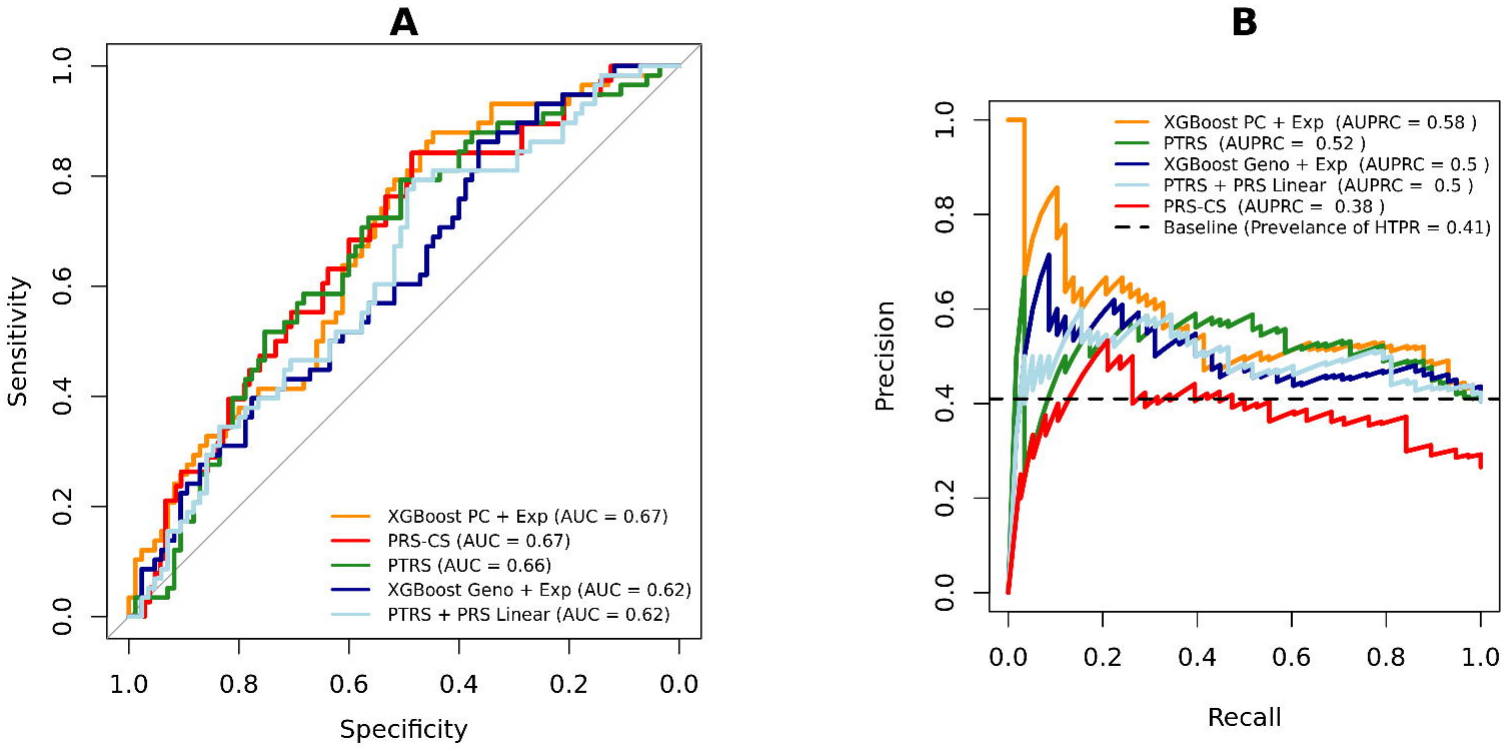
ROC and PRC Curves for each Model. (A) ROC curves comparing the trade-off between Specificity and Sensitivity for each model. The AUC for each model is described in the legend with each line indcating the ROC curve for each model seperated by color: Orange (XGBoost PCs + Expression), Red (PRS-CS), Green (PTRS), Dark Blue (XGBoost Genotypes + Expression), and Light Blue (PTRS + PRS Linear Regression). The gray line indicates the boundary of an AUC of 0.5, thus models above the line perform better than random chance and models below the line perform worse than random chance. (B) PRC curves comparing the trade-off between Recall and Precision for each model. The PRC for each model is described in the legend with each line indcating the PRC curve for each model seperated by color: Orange (XGBoost PCs + Expression), Red (PRS-CS), Green (PTRS), Dark Blue (XGBoost Genotypes + Expression), and Light Blue (PTRS + PRS Linear Regression). The dashed line indicates the incidence of HTPR in our clopidogrel cohort, thus models above the line perform better than random chance and models below the line perform worse than random chance.

**Table 2:** Metrics comparing general performance of predictive models for platelet aggregation. ^a^ RMSE calculated in GeneSTAR cohort to assess training loss for each of the models. For XGBoost models, these are the validation RMSE when 5-fold cross validation was performed. ^b^ Pearson correlation (P-Value) between predicted risk scores and PRU in the ACCOuNT clopidogrel cohort, ^c^ AUC (95% CI) for each model calculated in the ACCOuNT clopidogrel cohort using a definition of PRU>208 as HTPR, models are corrected for age, sex, diabetes, and CYP2C19*2 genotype. ^d^ AUPRC (95% CI) for each model calculated in the ACCOuNT clopidogrel cohort using a definition of PRU>208 as HTPR, models are corrected for age, sex, diabetes, and CYP2C19*2 genotype.

|  | PRS-CS | PTRS | PRS+PTRS Linear | XGBoost (Genotypes+Expression) | XGBoost (PCs + Expression) |
|---|---|---|---|---|---|
| Best Parameters | Φ=1E-6 | r<sup>2</sup>=0.1, P=1 | N/A | Lambda=100<br>Number of Estimators = 500<br>Minimum Child Weight = 1<br>Maximum Depth = 5<br>Learning Rate = 0.1<br>Gamma = 0<br>Alpha = 1 | Lambda=0.5<br>Number of Estimators = 400<br>Minimum Child Weight = 1<br>Maximum Depth = 4<br>Learning Rate = 0.01<br>Gamma = 0<br>Alpha = 0.1 |
| Number of Features with Non-Zero weights | 1,021,240 SNPs | 1,071 Genes | N/A | 5,358<br>(4,905 SNPs, 452 Genes, Age) | 764<br>(663 Genes, 100 PCs, Sex) |
| Training Root Mean Squared Error (RMSE)<sup>a</sup> | 0.35 | 0.99 | 0.35 | 0.79 | 0.86 |
| Correlation between Observed and Predicted PRU<sup>b</sup> | 0.080 (P=0.35) | -0.16 (P=0.05) | 0.14 (P=0.08) | 0.039 (P=0.64) | 0.26 (P=2E-3) |
| Area under the ROC Curve (AUC)<sup>c</sup> | 0.67<br>(95% CI: 0.57-0.77) | 0.66<br>(95% CI: 0.57-0.75) | 0.62<br>(95% CI: 0.53-0.72) | 0.62<br>(95% CI: 0.53-0.71) | 0.67<br>(95% CI: 0.59-0.76) |
| Area under Precision-Recall Curve (AUPRC)<sup>d</sup> | 0.38<br>(95% CI: 0.26-0.54) | 0.52<br>(95%CI: 0.40-0.65) | 0.50<br>(95%CI: 0.38-0.63) | 0.50<br>(95%CI: 0.38-0.64) | 0.58<br>(95%CI: 0.45-0.70) |

### Genes and SNPs related to platelet function and/or aggregation are highly weighted in the XGBoost model

Using the feature importance output from the XGBoost model, we found that 764 features had non-zero weights, with the full list of features and their weights in the supplement (Supplemental Table 9). The top 5 Genes and PC’s are shown ordered by their weights in the model (Figure 2). Within the top 5 highly-weighted genes are *GPX1, PEAR1* and *GSTM1*; genes that have been shown to influence platelet aggregation. PC80, the top weighted PC, included an African-specific SNP on chromosome 3, rs140530113 which is heavily weighted in this PC. Additionally, PC111 contained 2 top-contributing variants in *TBXA2R*, a gene that has been associated with platelet aggregation in prior studies. From our gProfiler analysis, we further identified that PC112 was enriched in the Platelet-Derived Growth Factor Receptor (PDGFR) signaling pathway (GO:0048008) (P_adj=_0.031). Mapping the input variant list back to specific genomic coordinates revealed that this enrichment was driven primarily by an intersection of *PDGFD* and tyrosine kinase-related genes (*EPHA6, MET*, and *ALK)*. Notably, these variants did not map to *CYP2C19* or other CYP450 genes, indicating that these genomic PCs capture a distinct, non-drug metabolism genetic axis that may influence PRU. A full list of significantly enriched pathways for each of the top 5 PCs are listed in the supplement (Supplemental Tables 10-14).

**Figure 2:**
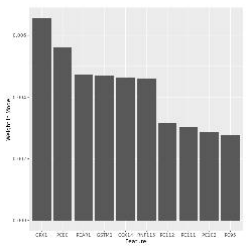
Feature Importance Plot showing the top 5 highly weighted genes and PCs in the XGBoost Model. X axis indcates the feature (gene or PC) and Y axis indicates the weight of the feature in the model.

### XGBoost model explains variability in clopidogrel response over clinical and genotypic predictors

Using linear regression models, we compared previously identified clinical and genotypic predictors of clopidogrel response (Baseline Models) to the risk scores we generated from the models we created. We found that a standard clinical model including age, sex, and diabetes only explained 3.9% of the variance in clopidogrel response and a genotypic model including *CYP2C19*\*2, *CYP2C19*\*17, rs1045642 in *ABCB1*, rs2046934 in *P2YR12*, rs7807369 in *THSD7A*, and rs12041331 in *PEAR1* explained 8.1% of the variance in clopidogrel response (Table 3). Furthermore, using solely SNP (PRS-CS), gene expression (PTRS), or a linear combination of SNP and gene expression data (PRS + PTRS) only added around 2% of variance explained over clinical and genotypic predictors (Table 3). The XGBoost model including PCs and imputed expression was able to explain an additional 8% in PRU variability over the combination of genotypic and clinical baseline model, a much larger increase than any other model tested (Table 3). The stepwise multivariate regression resulted in a final model including the XGBoost (PCs + Expression) risk scores, diabetes, *CYP2C19*\*2, rs1045642 in *ABCB1* with a total R^2^ of 0.16 for the combination of these variables (Table 4).

**Table 3:** Improvement to Proportion of Variability Explained by PRS and XGBoost Models. Table showing the individual proportion of variability explained by current clinical and genotypic models (which include Age, Sex, Diabetes, CYP2C19*2, CYP2C19*17, rs1045642 in ABCB1, rs2046934 in P2YR12, rs7807369 in THSD7A, and rs12041331 in PEAR1) as well as the change in proportion of variability explained by each model over standard clinical, genotypic, and a combination of genotypic and clinical variables (ΔR^2^).

| **Model Category** | **Model Description / Predictors** | **Total R<sup>2</sup>** | **ΔR<sup>2</sup> over clinical model** | **ΔR<sup>2</sup> over genotypic model** | **ΔR<sup>2</sup> over clinical and genotypic variables** |
|---|---|---|---|---|---|
| **Baselines** | Clinical Model | **0.039** | — | — | — |
|  | Genotypic Model (SNPs) | **0.081** | — | — | — |
|  | Combined Model (Clinical + Genotypic) | **0.096** | — | — | — |
| **Target Models** | PRS-CS | — | **0.021** | **0.021** | **0.020** |
|  | PTRS | — | **0.022** | **0.022** | **0.020** |
|  | PRS + PTRS (Linear) | — | **0.022** | **0.022** | **0.020** |
|  | XGBoost (Genotypes + Expression) | — | **0.0027** | **0.0031** | **0.0050** |
|  | XGBoost (PCs + Expression) | — | **0.077** | **0.068** | **0.082** |

**Table 4:**
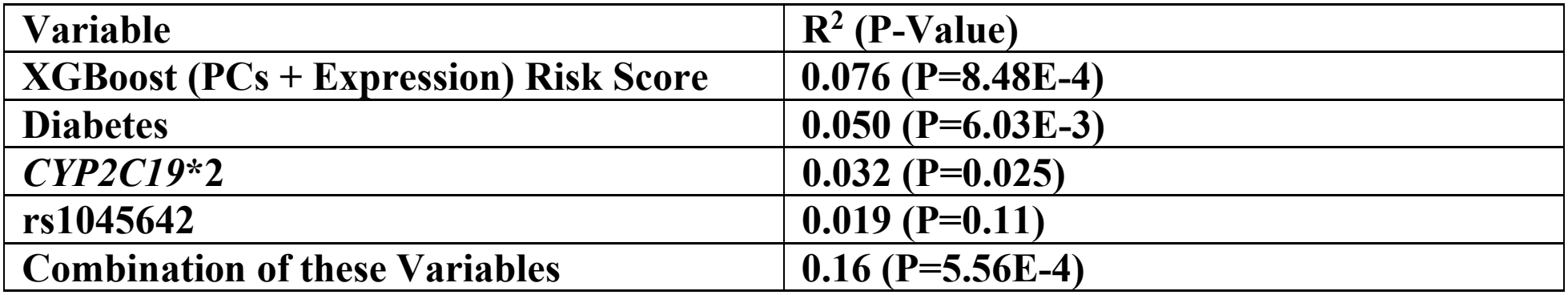
Optimal predictors of clopidogrel response in ACCOuNT cohort optimized for AIC. The table shows the partial R^2^ explained by each individual predictor of clopidogrel response with the significance of the coefficient estimate (P-value) as well as the total R^2^ explained by the linear combination of these variables.

## Discussion

Using an XGBoost-based prediction model, we were able to improve prediction of clopidogrel response in our AA cohort by 8% over a combination of known genotypic and clinical predictors. Furthermore, the model’s risk score had a significant positive correlation with PRU and added variability over standard predictors in an independent clopidogrel cohort, increasing the confidence of the model’s predictability. This is a novel approach as many studies have looked at genotypic predictors of clopidogrel response, and some studies have looked at transcriptomic predictors of clopidogrel response, but none have looked at the effects of the combination of these predictors. Moreover, we used endophenotypes from a population-based study to help inform our prediction model. This allowed us to infer predictors of platelet biology missing in many standard pharmacogenomics GWAS but preserve known predictors of drug metabolism. Our study was able to gain a more comprehensive view of clopidogrel response variability by using a multi omic approach and combining predictors that affect drug response and platelet aggregation. Since patient genomic information is becoming more commonplace, by using a model that leverages imputed gene expression from genotypes, we have expanded the utility of our model to patients who typically do not have platelet RNA-sequencing available.

Through analyzing the important features of our model, we found novel predictors of clopidogrel response. Changes in expression for the top genes (*GPX1, PEAR1*, and *GSTM1)* have all been shown to be involved in platelet aggregation. Both *GPX1* and *GSTM1* knockdown or loss have been shown to have an increase in oxidative stress which can lead to an accumulation of reactive oxygen species that promote platelet dysfunction and aggregation.^50-53^ *GPX1* and *GSTM1* have not been associated with antiplatelet response. *PEAR1* is a well-known and major participant in contact-dependent platelet aggregation, and patients with higher *PEAR1* expression have been shown to have a higher risk of MACE and increased platelet aggregation in prior studies.^54^ *PEAR1* expression has also been linked to poor response to antiplatelet therapy, with patients having higher *PEAR1* expression due to having the G allele of rs12041331 having worse responses to aspirin and clopidogrel compared to patients with normal *PEAR1* expression.^54^ However, this intronic variant has not been shown to change the gene expression of *PEAR1* and was not shown to be associated with cardiovascular or bleeding events in the secondary analysis of the ASPREE trial ^55^. Our finding may reflect that a combination of regulatory variants is more likely to contribute to platelet function and clinical response in AAs.

Using gProfiler and loading weights for our genomic PCs we identified that a top weighted PC, PC112, was significantly enriched for the PDGFR signaling pathway (P_adj_ = 0.031) driven by SNPs in the *MET, ALK, EPHA6*, and *PDGFD* loci. This receptor tyrosine kinase (RTK) network promotes downstream crosstalk through the PI3K/Akt and MAPK cascades ^56,57^, providing parallel cellular signaling pathways that can sustain platelet granule release and calcium mobilization ^58,59^. By amplifying these alternative activation networks, the hyper-represented PDGFR pathway has potential to bypass adenosine diphosphate (ADP) blockade achieved by clopidogrel at the P2Y12 receptor ^60,61^. In PC 111, we found top-contributing variants within *TBXA2R*. Variants within *TBXA2R* have not previously been associated with clopidogrel response but have been associated to aspirin response ^62^ and with influencing platelet aggregation by limiting the receptor’s ability to bind to thromboxane A2^63^, a crucial platelet activator. This can lead to reduced platelet aggregation. Using the features that our model prioritized, we can conduct further functional studies to identify the exact mechanisms that these predictors have on clopidogrel response.

One major limitation of our model is our sample size, both training and testing. This limits the generalizability of our model to other clopidogrel patients. Furthermore, as machine learning models including XGBoost are very sensitive to high-dimensional data, we performed strict feature engineering and cross-validation to ensure the model was not just learning noise. Further, we performed dimensionality reduction on our genotype data using PC’s which increased predictability due to the decrease in noise in the model. While the model did achieve very good predictability in our independent clopidogrel cohort, the use of PC’s as a proxy for genotypes in the best preforming XGBoost model limits interpretability. This is somewhat mitigated by using PLINK, in which the weights of all SNPs that contributed to each PC can be interrogated. However, PCs are highly dependent on the cohort used to calculate these vectors. Further validation in larger clopidogrel cohorts is needed to confirm the generalizability of our model.

In summary, we have identified novel predictors and generated a novel method for predicting clopidogrel response. This finding underlies the importance of considering multi omic approaches when generating predictions of drug response and the need for further studies to be done in minority populations to personalize dosing regimens for clopidogrel and other medications.

## Data Availability

Summary statistics for all models may be found in a data supplement available with the online version of this article. Genomics data from the ACCOuNT clopidogrel cohort have been deposited to https://gen3.datacommons.io/discovery/ACCOuNT_Clopidogrel_Arm. GeneSTAR data was accessed through dbGAP (phs001218.v3.p1)

## Acknowledgements

This work was supported by the National Institute of Diabetes and Digestive and Kidney Diseases (U2CDK129917 and TL1DK132769), and the National Institute on Minority Health and Health Disparities (1U54MD010723-01).

## Authorship and Conflict-of-Interest Statements

A.S. and M.A.P. conceived the project and wrote the manuscript. A.S. conducted the computational analyses and made the figures. C.A. and G.Y. contributed to analysis of ACCOuNT data. L.B., L.Y., N.F., A.B., E.A.N., T.J.O., M.T., L.G., T.E.K., D.O.M., J.A.J., and L.H.C. contributed to the acquisition of ACCoUNT and IWPC data and helped with edits to the drafts of the manuscript. J.M. helped with edits and drafts of the manuscript.

The authors declare no competing interests.

## References

1. Cencer S, Packard L, Davis A, et al. Prevalence of Aspirin or Clopidogrel Pharmacological Resistance in Ischemic Stroke: A Step Toward Precision Medicine. CNS Neurosci Ther. 2025;31(3):e70343.

2. Nguyen TA, Diodati JG, Pharand C. Resistance to clopidogrel: a review of the evidence. J Am Coll Cardiol. 2005;45(8):1157–1164.

3. Fath AR, Qureshi B, Aglan A, et al. Contemporary Trends in High-Potency P2Y12 Receptor Inhibitor Use Among Patients With Acute Myocardial Infarction Undergoing Percutaneous Coronary Intervention. J Am Heart Assoc. 2026;15(7):e047683.

4. Nguyen T, Frishman WH, Nawarskas J, Lerner RG. Variability of response to clopidogrel: possible mechanisms and clinical implications. Cardiol Rev. 2006;14(3):136–142.

5. Yang G, Alarcon C, Chanfreau C, et al. Investigation of Genomic and Transcriptomic Risk Factors of Clopidogrel Response in African Americans. Clin Pharmacol Ther. 2025;117(5):1313–1324.

6. Backman JD, O’Connell JR, Tanner K, et al. Genome-wide analysis of clopidogrel active metabolite levels identifies novel variants that influence antiplatelet response. Pharmacogenet Genomics. 2017;27(4):159–163.

7. Haj Saleh N, L AY. The frequencies of CYP2C19*2, *3, and *17 alleles and their impact on the clinical efficacy of doubled maintenance dose of clopidogrel in Syrian patients with coronary artery disease. BMC Cardiovasc Disord. 2025;25(1):330.

8. Shuldiner AR, O’Connell JR, Bliden KP, et al. Association of cytochrome P450 2C19 genotype with the antiplatelet effect and clinical efficacy of clopidogrel therapy. JAMA. 2009;302(8):849–857.

9. Cresci S, Depta JP, Lenzini PA, et al. Cytochrome p450 gene variants, race, and mortality among clopidogrel-treated patients after acute myocardial infarction. Circ Cardiovasc Genet. 2014;7(3):277–286.

10. Dahl ML, Gunes A. Implications of Inter-Individual Differences in Clopidogrel Metabolism, with Focus on Pharmacogenetics. Pharmaceuticals (Basel). 2010;3(4):782–794.

11. Khan A, Turchin MC, Patki A, et al. Genome-wide polygenic score to predict chronic kidney disease across ancestries. Nat Med. 2022;28(7):1412–1420.

12. Guo B, Cai Y, Kim D, et al. Polygenic risk score for type 2 diabetes shows context-dependent effects across populations. Nat Commun. 2025;16(1):8632.

13. Koido M, Kawakami E, Fukumura J, et al. Polygenic architecture informs potential vulnerability to drug-induced liver injury. Nat Med. 2020;26(10):1541–1548.

14. Wang Y, Tsuo K, Kanai M, Neale BM, Martin AR. Challenges and Opportunities for Developing More Generalizable Polygenic Risk Scores. Annu Rev Biomed Data Sci. 2022;5:293–320.

15. Lewis JP, Backman JD, Reny JL, et al. Pharmacogenomic polygenic response score predicts ischaemic events and cardiovascular mortality in clopidogrel-treated patients. Eur Heart J Cardiovasc Pharmacother. 2020;6(4):203–210.

16. Koch S, Schmidtke J, Krawczak M, Caliebe A. Clinical utility of polygenic risk scores: a critical 2023 appraisal. J Community Genet. 2023;14(5):471–487.

17. Eshetie S, Choi KW, Hypponen E, Benyamin B, Lee SH. Integrative multi-omics analysis to gain new insights into COVID-19. Sci Rep. 2024;14(1):29803.

18. Singh A, Zhong Y, Nahlawi L, et al. Incorporation of DNA methylation into eQTL mapping in African Americans. Pac Symp Biocomput. 2021;26:244–255.

19. Yang Y, Xu S, Jia G, et al. Integrating genomics and proteomics data to identify candidate plasma biomarkers for lung cancer risk among European descendants. Br J Cancer. 2023;129(9):1510–1515.

20. Mustaq M, Ahmed N, Mahbub S, et al. Predicting Alzheimer’s Trajectory: A Multi-PRS Machine Learning Approach for Early Diagnosis and Progression Forecasting. medRxiv. 2023:2023.2011.2028.23299110.

21. Elgart M, Lyons G, Romero-Brufau S, et al. Non-linear machine learning models incorporating SNPs and PRS improve polygenic prediction in diverse human populations. Commun Biol. 2022;5(1):856.

22. Becker DM, Segal J, Vaidya D, et al. Sex differences in platelet reactivity and response to low-dose aspirin therapy. JAMA. 2006;295(12):1420–1427.

23. Becker LC, Becker DM, Pearson TA, Fintel DJ, Links J, Frank TL. Screening of asymptomatic siblings of patients with premature coronary artery disease. Circulation. 1987;75(3 Pt 2):II14–17.

24. Vaidya D, Yanek LR, Moy TF, Pearson TA, Becker LC, Becker DM. Incidence of coronary artery disease in siblings of patients with premature coronary artery disease: 10 years of follow-up. Am J Cardiol. 2007;100(9):1410–1415.

25. Taliun D, Harris DN, Kessler MD, et al. Sequencing of 53,831 diverse genomes from the NHLBI TOPMed Program. Nature. 2021;590(7845):290–299.

26. Faraday N, Yanek LR, Mathias R, et al. Heritability of platelet responsiveness to aspirin in activation pathways directly and indirectly related to cyclooxygenase-1. Circulation. 2007;115(19):2490–2496.

27. Kammers K, Taub MA, Rodriguez B, et al. Transcriptional profile of platelets and iPSC-derived megakaryocytes from whole-genome and RNA sequencing. Blood. 2021;137(7):959–968.

28. Chen S. fastp 1.0: An ultra-fast all-round tool for FASTQ data quality control and preprocessing. Imeta. 2025;4(5):e70078.

29. Dobin A, Davis CA, Schlesinger F, et al. STAR: ultrafast universal RNA-seq aligner. Bioinformatics. 2013;29(1):15–21.

30. Patro R, Duggal G, Love MI, Irizarry RA, Kingsford C. Salmon provides fast and bias-aware quantification of transcript expression. Nat Methods. 2017;14(4):417–419.

31. Soneson C, Love MI, Robinson MD. Differential analyses for RNA-seq: transcript-level estimates improve gene-level inferences. F1000Res. 2015;4:1521.

32. Friedman PN, Shaazuddin M, Gong L, et al. The ACCOuNT Consortium: A Model for the Discovery, Translation, and Implementation of Precision Medicine in African Americans. Clin Transl Sci. 2019;12(3):209–217.

33. Sakayori T, Nakanishi R, Shoda K, et al. Comparative study of four platelet function tests conducted using two systems in neuroendovascular patients. Sci Rep. 2025;15(1):33437.

34. Johnson AD, Yanek LR, Chen MH, et al. Genome-wide meta-analyses identifies seven loci associated with platelet aggregation in response to agonists. Nat Genet. 2010;42(7):608–613.

35. Vilhjalmsson BJ, Yang J, Finucane HK, et al. Modeling Linkage Disequilibrium Increases Accuracy of Polygenic Risk Scores. Am J Hum Genet. 2015;97(4):576–592.

36. Ge T, Chen CY, Ni Y, Feng YA, Smoller JW. Polygenic prediction via Bayesian regression and continuous shrinkage priors. Nat Commun. 2019;10(1):1776.

37. Purcell S, Neale B, Todd-Brown K, et al. PLINK: a tool set for whole-genome association and population-based linkage analyses. Am J Hum Genet. 2007;81(3):559–575.

38. Stegle O, Parts L, Durbin R, Winn J. A Bayesian framework to account for complex non-genetic factors in gene expression levels greatly increases power in eQTL studies. PLoS Comput Biol. 2010;6(5):e1000770.

39. Gamazon ER, Wheeler HE, Shah KP, et al. A gene-based association method for mapping traits using reference transcriptome data. Nat Genet. 2015;47(9):1091–1098.

40. Liang Y, Pividori M, Manichaikul A, et al. Polygenic transcriptome risk scores (PTRS) can improve portability of polygenic risk scores across ancestries. Genome Biol. 2022;23(1):23.

41. Maas D, Willems LH, Kranendonk J, Kramers C, Warle MC. Impact of CYP2C19 Genotype Status on Clinical Outcomes in Patients with Symptomatic Coronary Artery Disease, Stroke, and Peripheral Arterial Disease: A Systematic Review and Meta-Analysis. Drugs. 2024;84(10):1275–1297.

42. Pan Y, Chen W, Wang Y, et al. Association Between ABCB1 Polymorphisms and Outcomes of Clopidogrel Treatment in Patients With Minor Stroke or Transient Ischemic Attack: Secondary Analysis of a Randomized Clinical Trial. JAMA Neurol. 2019;76(5):552–560.

43. Yang HH, Chen Y, Gao CY. Associations of P2Y12R gene polymorphisms with susceptibility to coronary heart disease and clinical efficacy of antiplatelet treatment with clopidogrel. Cardiovasc Ther. 2016;34(6):460–467.

44. Xu K, Ye S, Zhang S, et al. Impact of Platelet Endothelial Aggregation Receptor-1 Genotypes on Platelet Reactivity and Early Cardiovascular Outcomes in Patients Undergoing Percutaneous Coronary Intervention and Treated With Aspirin and Clopidogrel. Circ Cardiovasc Interv. 2019;12(5):e007019.

45. Reimand J, Kull M, Peterson H, Hansen J, Vilo J. g:Profiler--a web-based toolset for functional profiling of gene lists from large-scale experiments. Nucleic Acids Res. 2007;35(Web Server issue):W193–200.

46. Cunningham F, Achuthan P, Akanni W, et al. Ensembl 2019. Nucleic Acids Res. 2019;47(D1):D745–D751.

47. Ashburner M, Ball CA, Blake JA, et al. Gene ontology: tool for the unification of biology. The Gene Ontology Consortium. Nat Genet. 2000;25(1):25–29.

48. Kanehisa M, Sato Y, Furumichi M, Morishima K, Tanabe M. New approach for understanding genome variations in KEGG. Nucleic Acids Res. 2019;47(D1):D590–D595.

49. Fabregat A, Jupe S, Matthews L, et al. The Reactome Pathway Knowledgebase. Nucleic Acids Res. 2018;46(D1):D649–D655.

50. Freedman JE. Oxidative stress and platelets. Arterioscler Thromb Vasc Biol. 2008;28(3):s11–16.

51. Levy R, Le TH. Role of GSTM1 in Hypertension, CKD, and Related Diseases across the Life Span. Kidney360. 2022;3(12):2153–2163.

52. Cheah LT, Hindle MS, Khalil JS, Duval C, Unsworth AJ, Naseem KM. Platelet Reactive Oxygen Species, Oxidised Lipid Stress, Current Perspectives, and an Update on Future Directions. Cells. 2025;14(7).

53. Jang JY, Min JH, Chae YH, et al. Reactive oxygen species play a critical role in collagen-induced platelet activation via SHP-2 oxidation. Antioxid Redox Signal. 2014;20(16):2528–2540.

54. Lewis JP, Ryan K, O’Connell JR, et al. Genetic variation in PEAR1 is associated with platelet aggregation and cardiovascular outcomes. Circ Cardiovasc Genet. 2013;6(2):184–192.

55. Lewis JP, Riaz M, Xie S, et al. Genetic Variation in PEAR1, Cardiovascular Outcomes and Effects of Aspirin in a Healthy Elderly Population. Clin Pharmacol Ther. 2020;108(6):1289–1298.

56. Lemmon MA, Schlessinger J. Cell signaling by receptor tyrosine kinases. Cell. 2010;141(7):1117–1134.

57. Heldin CH, Westermark B. Mechanism of action and in vivo role of platelet-derived growth factor. Physiol Rev. 1999;79(4):1283–1316.

58. Zheng TJ, Parra-Izquierdo I, Reitsma SE, et al. Platelets and tyrosine kinase inhibitors: clinical features, mechanisms of action, and effects on physiology. Am J Physiol Cell Physiol. 2022;323(4):C1231–C1250.

59. Woulfe DS. Akt signaling in platelets and thrombosis. Expert Rev Hematol. 2010;3(1):81–91.

60. Jiang XL, Samant S, Lesko LJ, Schmidt S. Clinical pharmacokinetics and pharmacodynamics of clopidogrel. Clin Pharmacokinet. 2015;54(2):147–166.

61. Gachet C. P2Y(12) receptors in platelets and other hematopoietic and non-hematopoietic cells. Purinergic Signal. 2012;8(3):609–619.

62. Forgerini M, Gini ALR, Lemos IH, et al. The Impact of TBXA2R Gene Variants on the Risk of Aspirin-Induced Upper Gastrointestinal Bleeding: A Case-Control Study. Hosp Pharm. 2024;59(6):666–676.

63. Kamae T, Kiyomizu K, Nakazawa T, et al. Bleeding tendency and impaired platelet function in a patient carrying a heterozygous mutation in the thromboxane A2 receptor. J Thromb Haemost. 2011;9(5):1040–1048.

