## Supplemental Figures/Methods for "BEYOND *CYP2C19*: A MULTI-OMICS MACHINE LEARNING MODEL FOR CLOPIDOGREL RESPONSE IN AFRICAN AMERICANS"

**Supplemental Methods**

**ACCOuNT Cohort**

The ACCOuNT cohort consists of AAs on a 75mg regimen of clopidogrel taken orally. All patients are older than 18 years of age and were on clopidogrel for longer than 3 months. Participants were excluded from the study if they had a hemoglobin<7.0 g/dL at enrollment, life expectancy < 8 weeks, active cancer diagnosis, inability or unwillingness to comply with study protocols, history of significant bleeding that required hospitalization 6 months prior to the start of the study, contraindications to treatment with anticoagulants, platelet count < 100,000 mm^3^, history or current alcohol/drug abuse within 1 year of enrollment, history of hypersensitivity to clopidogrel, concurrent therapy with another antiplatelet (low doses of Aspirin and NSAIDs are permissible). The cohort is comprised of patients from several different sites detailed below and has 171 total patients. 28 patients were excluded from this analysis due to missing values. Clinical and demographic factors that have previously been associated with clopidogrel reponse were gathered from ACCOuNT sites for all participants if they were available.

| ACCOuNT Site | Number of Patients |
| --- | --- |
| Northwestern University, Chicago, IL | 46 |
| University of Illinois, Chicago, IL | 18 |
| University of Chicago, Chicago, IL | 18 |
| Veterans Affairs, Washington, DC | 57 |
| George Washington University, Washington, DC | 31 |

**List of all ACCOuNT Sites that ACCOuNT Clopidogrel participants originated from and number of patients that each site contributed.**

| **Clinical or Demographic Variable** | **Possible Values and Units** |
| --- | --- |
| Sex | - M for Male - F for Female - MD for Missing Data |
| Age | Reported in Years |
| Height | Reported in Centimeters (cm) |
| Weight | Reported in Kilograms (kg) |
| List of Comorbidities | List of diseases that are co-occuring in patient |
| Has Diabetes | - 1 for Type 1 Diabetes - 2 for Type 2 Diabetes - 0 for Not Present - MD for Missing Data |
| Has Congestive Heart Failure or Cardiomyopathy | - Y for yes - N for no - MD for missing data |
| Has Valve Replacement | - Y for yes - N for no - MD for missing data |
| Has Hypertension | - Y for yes - N for no - MD for missing data |
| Has Hypercholesteremia | - Y for yes - N for no - MD for missing data |
| Is a Current Smoker | - Y for yes - N for no - MD for missing data |
| Is a Former Smoker | - Y for yes - N for no - MD for missing data |
| How Long Has Patient Been a Smoker | Reported in Years |
| Alcohol Use | - 0 for None - 1 for Rare, fewer than 12 drinks in the past year - 2 for Infrequent, 1 to 13 drinks per month - 3 for Moderate, 4 to 14 drinks per week - 4 for Frequent, more than 2 drinks per day - MD for Missing Data |
| Indication for Clopidogrel Treatment | - Acute Coronary Syndrome - Coronary Artery Disease - Ischemic Stroke - Peripheral Arterial Disease - MD for Missing data |
| Indication for PCI | - Stable and no PCI - ACS and no PCI - Stable and PCI - ACS and PCI - MD for Missing Data |
| Prior PCI | - Yes - No - MD for Missing Data |
| Prior MI | - Yes - No - MD for Missing Data |
| Clopidogrel Dose | Reported in milligrams/week (mg/wk) |
| Time on Treatment at Enrollment | Reported in days |
| Aspirin Use | - Y for Yes - N for No - MD for Missing Data |
| Aspirin Daily Dose | Reported in milligrams/day (mg/day) |
| Clopidogrel Use | - Y for Yes - N for No - MD for Missing Data |
| Dipyridamole Use | - Y for Yes - N for No - MD for Missing Data |
| Acetaminophen or Paracetamol (Tylenol) | - Y for Yes - N for No - MD for Missing Data |
| Acetaminophen/Paracetamol Daily Dose | Reported in milligrams/day (mg/day) |
| NSAID Use | - Y for Yes - N for No - MD for Missing Data |
| NSAID Daily Dose | Reported in milligrams/day (mg/day) |
| Proton Pump Inhibitor Use | - Y for Yes - N for No - MD for Missing Data |
| Proton Pump Inhibitor Used | - 1 for esomeprazole - 2 for lansoprazole - 3 for Omeprazole - 4 for Pantoprazole - 5 for Rabeprazole - 6 for Others - MD for Missing Data |
| Statins | - Y for Yes - N for No - MD for Missing Data |
| GpIIb/IIIa | - Y for Yes - N for No - MD for Missing Data |
| Warfarin | - Y for Yes - N for No - MD for Missing Data |
| SSRIs | - Y for Yes - N for No - MD for Missing Data |
| SNRIs | - Y for Yes - N for No - MD for Missing Data |
| Fluconazole | - Y for Yes - N for No - MD for Missing Data |
| Voriconazole | - Y for Yes - N for No - MD for Missing Data |
| Ritonavir | - Y for Yes - N for No - MD for Missing Data |
| Efavirenz | - Y for Yes - N for No - MD for Missing Data |
| Barbiturates | - Y for Yes - N for No - MD for Missing Data |
| Phenytoin (Dilantin) Use | - Y for Yes - N for No - MD for Missing Data |
| Rifampin or Rifampicin Use | - Y for Yes - N for No - MD for Missing Data |
| Herbal Medications, Vitamins, Supplements Use | - Y for Yes - N for No - MD for Missing Data |
| Bleeding Academic Research Consortium (BARC) bleeding score | - Type 0: No Bleed - Type 2: any overt, actionable sign of hemorrhage (eg, more bleeding than would be expected for a clinical circumstance, including bleeding found by imaging alone) that does not fit the criteria for type 3, 4, or 5 but does meet at least one of the following criteria: (1) requiring nonsurgical, medical intervention by a healthcare professional, (2) leading to hospitalization to increase level of care, or (3) prompt evaluation. - Type 3a: Overt bleeding plus hemoglobin drop of 3 to 5 g/dL* (provided hemoglobin drop is related to bleed), Any transfusion with overt bleeding - Type 3b: Overt bleeding plus hemoglobin drop greater than or equal to 5 g/dL (provided hemoglobin drop is related to bleed), Cardiac tamponade, Bleeding requiring surgical intervention for control (excluding dental/nasal/skin/hemorrhoid), Bleeding requiring intravenous vasoactive agents - Type 3c: Intracranial hemorrhage (does not include microbleeds or hemorrhagic transformation, does include intraspinal), Subcategories confirmed by autopsy or imaging or lumbar puncture, intraocular bleeding compromising vision. - Type 5: Fatal bleed. - Missing Data/not known = MD |
| Time to Bleeding Event | Calculated by Date of Bleeding Event – Enrollment Date (units are days) |
| MACE | - Y for Yes - N for No - MD for Missing Data |
| Time to MACE | Calculated by Date of MACE – Enrollment Date (units are days) |
| Patient Deceased? | - Y for Yes - N for No - MD for Missing Data |
| Time to Death | - Calculated by Date of Death – Enrollment Date (units are days) - MD for Missing Data |
| Verify Now ADP stimulated aggregation (PRU) | - Taken while on Maintence dose of Clopidogrel |
| Time Interval Between Loading Dose and PRU measurement | Reported in Days |
| BUN | Reported in milligrams per deciliter (mg/dL) |
| Platelet Count | Reported in cells/microliter (cells/µL) |
| Platelet Count on Clopidogrel | Reported in cells/microliter (cells/µL) |
| Mean Platelet Volume | Reported in femtoliter (fL) |
| Mean Platelet Volume on Clopidogrel | Reported in femtoliter (fL) |
| Hemoglobin | Reported in grams/deciliter (g/dL) |
| Hemoglobin on Clopidogrel | Reported in grams/deciliter (g/dL) |

**Variables collected by the ACCOuNT Cohort Sites.** List of Clinical and Demographic variables that have been shown to be related to stable warfarin dose in prior studies that have been collected by ACCOuNT sites. Variable Names and the values/units reported are listed in the table.

**Pre-imputation QC**

Pre-imputation QC was performed prior to imputation with the TOPMed Imputation Server for the ACCOuNT cohort. First, we applied a filter on SNPs with a call rate below 0.95 and missingness greater than 0.05 and no SNPs were excluded from the analysis due to this threshold. Next, a minor allele frequency (MAF) threshold of 0.05 was applied so only SNPs with a MAF>0.05 were retained which removed 6,966,233 SNPs from the analysis. We excluded 311 SNPs that failed the Hardy-Weinberg Equilibrium (HWE) test (HWEp-value < 1E-6). SNPs on X and Y chromosomes as well as mitochondrial SNPs were removed. Genome-wide genotypes for all patients were used to determine sex misspecification and identity by descent (IBD). No samples were removed due to sex misspecification, IBD<0.125, genotype call rate<0.95, or missingness>0.05.

**Post-Imputation QC**

We performed post-imputation QC for the ACCOuNT cohort retaining 16,134,024 SNPs with an imputation quality score (INFO) > 0.8, minor allele frequency (MAF) >0.01, and Hardy-Weinbergp-value >1E-6.

**GeneSTAR Cohort Detailed Design**

Briefly, in the context of this study African American probands with documented early-onset coronary artery disease (CAD) were identified at the time of the event at ten Baltimore hospitals. Their apparently healthy family members (siblings, offspring of probands and siblings, and parents of the offspring) were enrolled. Eligible participants were interviewed by a nurse practitioner and self-reported their age and race. They underwent a cardiovascular history and physical examination and assessment of cardiovascular risk factors. Individuals with personal history of CAD, bleeding disorders, serious comorbidities, or who were taking anticoagulants, antiplatelet agents or nonsteriodal anti-inflammatory agents that could not be safely discontinued for two weeks prior to the study start were excluded. Individuals were also excluded if they had abnormal platelet count (<100,000/μL or > 500,000/μL) hematocrit (<30 %), or white blood cell count (>20,000/μL). The study was approved by the Johns Hopkins Institutional Review Board and all study participants gave informed consent.

Blood was obtained by venipuncture and collected into EDTA (for complete blood cell counts) or 3.2% sodium citrate (for platelet function testing). Platelet counts were determined by automated cell counter. Platelet-rich plasma was prepared from whole blood by centrifugation at 180 x g for 15 min, and platelet-poor plasma was prepared by centrifugation at 2000 x g for 10 min. Platelet counts were adjusted to 200,000/μL by diluting platelet-rich plasma with platelet-poor plasma. Optical aggregometry with platelet-rich plasma was used to measure platelet aggregation (0-100 %) and maximal aggregation was determined within 5 min of stimulating samples with adenosine diphosphate (ADP 10 μM).

**Traditional PRS Detailed Settings**

For P+T we performed a grid search with the LD pruning threshold (r^2^): [0.1, 0.2, 0.3, 0.5, and 0.8] and the p-value threshold: [0.1, 0.05, 0.03, 0.01, 0.005, 0.003, 0.001, 0.0005, 0.0003, 0.0001, 5E-5, 3E-5, 1E-5, 5E-6, 3E-6, 1E-6, and 1E-7] to filter out uninformative variants and reduce noise in the model and determine the most optimal r^2^ and p-value threshold. For LDPred, we also performed a grid search on the fraction of causal variants that the model uses as a prior to inform the model to determine the most optimal assumption for the fraction of causal variants for the model. We tested [0.5, 0.3, 0.2, 0.1, 0.05, 0.03, 0.02, 0.01, 0.005, 0.003 0.002, and 0.001] as possible values for the assumed fraction of causal variants. PRS-CS uses a global shrinkage parameter to filter out uninformative variants, leaving all SNPs with non-zero weights like a ridge regression. For PRS-CS, we performed a grid search on the shrinkage parameter (Φ) using the default PRS-CS grid: [0.01, 0.0001, and 0.000001] to determine the most optimal shrinkage parameter. For all traditional PRS methods, we used the 1000 Genomes Phase 3 AFR populations as the reference population for LD.

**PTRS Detailed Settings**

The clumping method uses gene-level correlations (r^2^) and TWAS p-value thresholds, and the elastic net uses alpha and lambda regularization to control noise in the model. For clumping we tested r^2^ values of [0.1, 0.2, 0.5, and 0.8] and p-value thresholds of [1e-7, 1e-6, 1e-5, 1e-4, 1e-3, 0.005, 0.01, 0.05, 0.1, 0.5, and 1]. For the elastic net version of PTRS, we tested alpha values of [0.1, 0.2, 0.5, 0.8, and 1] and offset values of [0, 0.3, 0.5, and 0.8].

**XGBoost Hyperparameter Tuning Settings**

For both XGBoost models, we performed hyperparameter tuning using RandomizedSearchCV from the sci-kitlearn package in Python version 3.10.12 with 250 iterations and 5-fold cross validation, fitting 1,250 possible models. The hyperparameters we tuned and possible values were: "max_depth": [3, 4, 5, 6, 8], "learning_rate": [0.01, 0.05, 0.1, 0.2], "gamma": [0, 0.1, 0.3, 1], "reg_lambda": [0.5,1,3,5,10,100], "min_child_weight": [1, 3, 5], "alpha": [0, 0.01, 0.1, 1, 10, 100], and "n_estimators": [30,50,100,200,400,500]. Both models were optimized for root mean squared error (rmse), which is the default error metric for regression based XGBoost model.

**Supplemental Figures**

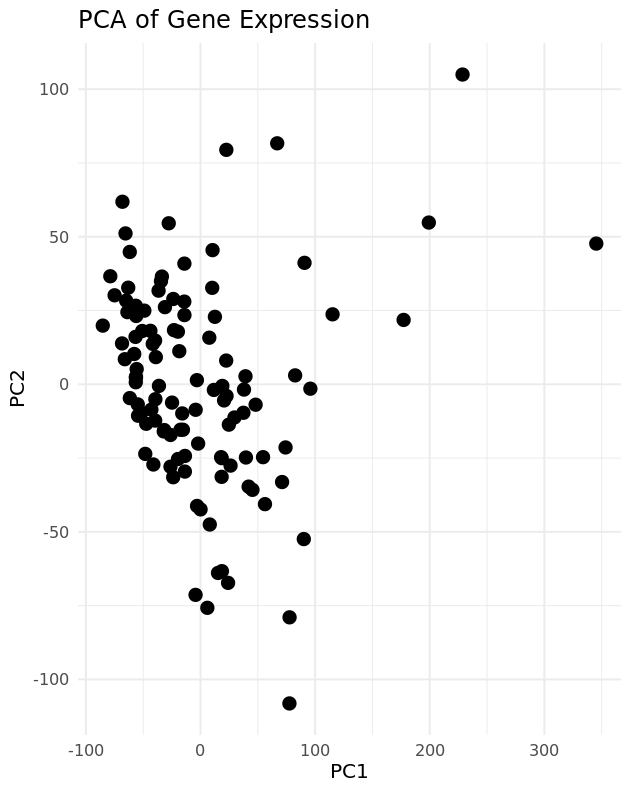

**Supplemental Figure 1: PCA Plot of Gene Expression.** PCA plot of gene expression showing that samples generally cluster together on global gene expression values and there are no major abnormalities or outliers.

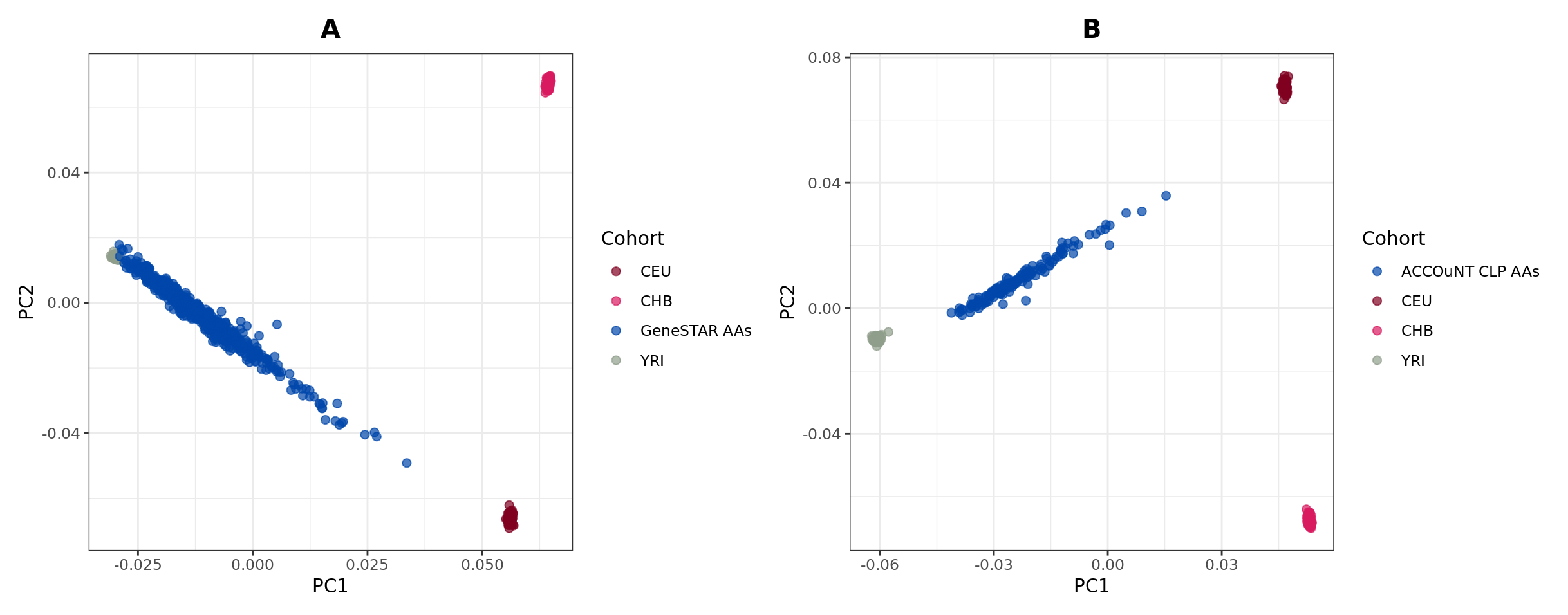
**Supplemental Figure 2: PCA Plots of Ancestry for the GeneSTAR and ACCOuNT cohorts. (A) PCA plot for GeneSTAR and (B) PCA plot for ACCOuNT cohort.** Plot shows that both AA cohorts (dark blue) cluster between the 1000 Genome CEU (burgundy) and 1000 Genome YRI (sage green) populations with the 1000 Genome CHB population (pink) being an outlier.

**Supplemental Tables Legends**

**Supplemental Table 1: List of Genes Input into PrediXcan model for Prediction (only the 1,295 genes with prediction p-value<0.05 and rho>0.1 were used in final model).** List of well predicted genes input into the PrediXcan model to predict platelet transcriptome in GeneSTAR and ACCOuNT cohorts.

**Supplemental Table 2: List of SNPs input to gProfiler for PC80 and their factor Loading.** Top 1000 SNPs by magnitude of factor loading contributing to PC80 that were input to gProfiler to conduct pathway analysis. A larger number for factor loadings mean more contribution to the PC. A positive sign indicates that an increase in allelic dose for that SNP will increase the component score while a negative sign indicates that a decrease in allelic dose for that SNP will increase the component score.

**Supplemental Table 3: List of SNPs input to gProfiler for PC112 and their factor Loading.** Top 1000 SNPs by magnitude of factor loading contributing to PC112 that were input to gProfiler to conduct pathway analysis. A larger number for factor loadings mean more contribution to the PC. A positive sign indicates that an increase in allelic dose for that SNP will increase the component score while a negative sign indicates that a decrease in allelic dose for that SNP will increase the component score.

**Supplemental Table 4: List of SNPs input to gProfiler for PC111 and their factor Loading.** Top 1000 SNPs by magnitude of factor loading contributing to PC111 that were input to gProfiler to conduct pathway analysis. A larger number for factor loadings mean more contribution to the PC. A positive sign indicates that an increase in allelic dose for that SNP will increase the component score while a negative sign indicates that a decrease in allelic dose for that SNP will increase the component score.

**Supplemental Table 5: List of SNPs input to gProfiler for PC102 and their factor Loading.** Top 1000 SNPs by magnitude of factor loading contributing to PC102 that were input to gProfiler to conduct pathway analysis. A larger number for factor loadings mean more contribution to the PC. A positive sign indicates that an increase in allelic dose for that SNP will increase the component score while a negative sign indicates that a decrease in allelic dose for that SNP will increase the component score.

**Supplemental Table 6: List of SNPs input to gProfiler for PC95 and their factor Loading.** Top 1000 SNPs by magnitude of factor loading contributing to PC95 that were input to gProfiler to conduct pathway analysis. A larger number for factor loadings mean more contribution to the PC. A positive sign indicates that an increase in allelic dose for that SNP will increase the component score while a negative sign indicates that a decrease in allelic dose for that SNP will increase the component score.

**Supplemental Table 7: Correlations between Clinical Variables and Platelet Aggregation for GeneSTAR Cohort.** Clinical Variables tested for association to platelet aggregation for potential confounding in the GeneSTAR cohort. Only Sex has a significant correlation to platelet aggregation (P=6.2E-3), however due to prior studies we included age, sex, and diabetes as covariates in our models even though age and diabetes were not significantly correlated to platelet aggregation.

**Supplemental Table 8: AUC, AUPRC, and ΔR² over clinical and genotypic variables for all Risk Score Models Generated.** Predictive metrics for all risk score models tested, AUC and AUPRC were determined by translating PRU to HTPR using a cutoff of PRU>208 defined as HTPR. ΔR² over clinical and genotypic variables was used to determine each model’s value over what is currently used to predict clopidogrel response. The clinical variables used were age, sex, and diabetes and the genotypic variables used were CYP2C19*2*, CYP2C19**17, rs1045642 in *ABCB1*, rs2046934 in *P2YR12*, rs7807369 in *THSD7A*, and rs12041331 in *PEAR1*.

**Supplemental Table 9: Feature Importances from XGBoost Model for each feature inputted into XGBoost PC's + Expression Model**. Feature Importance weights for all features inputted into final XGBoost (PC’s + Expression) Model. 764 features had non-zero weights and made contributions to the final model’s risk score calculation.

**Supplemental Table 10: Significantly Enriched Pathways from Over-representation Analysis for PC80.** Pathways that were found to be significantly enriched from the SNPs significantly contributing to PC80 in the final model. Listed are the pathways, source, adjusted P-value, and the SNPs that contribute to that pathway.

**Supplemental Table 11: Significantly Enriched Pathways from Over-representation Analysis for PC112.** Pathways that were found to be significantly enriched from the SNPs significantly contributing to PC112 in the final model. Listed are the pathways, source, adjusted P-value, and the SNPs that contribute to that pathway.

**Supplemental Table 12: Significantly Enriched Pathways from Over-representation Analysis for PC111.** Pathways that were found to be significantly enriched from the SNPs significantly contributing to PC111 in the final model. Listed are the pathways, source, adjusted P-value, and the SNPs that contribute to that pathway.

**Supplemental Table 13: Significantly Enriched Pathways from Over-representation Analysis for PC102.** Pathways that were found to be significantly enriched from the SNPs significantly contributing to PC102 in the final model. Listed are the pathways, source, adjusted P-value, and the SNPs that contribute to that pathway.

**Supplemental Table 14: Significantly Enriched Pathways from Over-representation Analysis for PC95.** Pathways that were found to be significantly enriched from the SNPs significantly contributing to PC95 in the final model. Listed are the pathways, source, adjusted P-value, and the SNPs that contribute to that pathway.
